# Facility childbirth and the quality of the facility stay in Bangladesh, 2019 to 2025: a repeated cross-sectional analysis of two nationally representative surveys

**DOI:** 10.64898/2026.12.24.26371427

**Authors:** Mohammad Khalid Hasan, Ashika Sultana, Md Khairul Islam, Fahima Sharmin Hossain, S. M. Ashraful Haque, Khujjista Akhter, Raihan Kamal Galib, Kamran ul Baset

## Abstract

Facility childbirth has expanded rapidly across South Asia, but whether the care inside those facilities has kept pace is rarely measured. We compared its coverage with two measurable features of the facility stay, its length and whether mother and baby were checked before discharge, across the two most recent Bangladesh Multiple Indicator Cluster Surveys: 9,285 and 9,542 women with a live birth in the preceding two years, of whom 4,815 and 6,675 delivered in a health facility. Outcomes were discharge before the mode-specific minimum stay, 24 hours after a vaginal birth and 72 hours after a caesarean, and the absence of a recorded pre-discharge check. Analyses accounted for the survey design, were adjusted for maternal and household characteristics, and were stratified by mode of delivery and by sector. Facility delivery rose from 53.4% to 71.2% of recent births, caesarean from 67.4% to 72.8% of facility births, and private care from 70.2% to 76.2%. The composite indicator of a stay below the minimum did not move (16.4% to 17.5%; adjusted odds ratio 1.04, 95% CI 0.92 to 1.16), but within each mode it rose, to 48.1% after vaginal birth (aOR 1.25, 1.06 to 1.47) and 6.1% after caesarean (aOR 1.54, 1.21 to 1.97). A decomposition attributed the flat composite to the shift towards caesarean, which concealed a within-stratum deterioration of 3.32 percentage points. Missing pre-discharge checks rose from 17.4% to 20.7% (aOR 1.22, 1.09 to 1.37). Coverage and quality moved in opposite directions.

## 1. Introduction

Mode and place of delivery has changed faster in South Asia than almost any other feature of maternal care. Moving births from the home into health facilities was the central strategy of the safe motherhood era, on the reasoning that a facility can do what a home cannot: detect haemorrhage, resuscitate a newborn, perform a caesarean. That reasoning holds only if the facility delivers the care it is capable of. The Lancet Global Health Commission on High-Quality Health Systems argued that quality, not access, had become the binding constraint on survival in low- and middle-income countries, and that coverage indicators can rise while the care behind them thins out (Kruk et al., 2018). Miller et al. (2016) described the same problem as the coexistence of care that arrives too little and too late with care given too much and too soon, and argued that rising facility birth makes the second failure more likely.

Two features of the facility stay can be measured in household surveys and both bear on survival. The first is how long the woman stays. Most maternal and newborn deaths occur in the first 24 hours after birth, and the World Health Organization (2022) recommends at least 24 hours of facility care after an uncomplicated vaginal birth. Campbell et al. (2016) compiled length of stay in 92 countries and found the proportion discharged too early, under 24 hours after a vaginal birth and under 72 hours after a caesarean, ranged from 0.2% to 83% and from 1% to 75%, and argued that a facility birth confers little benefit if the woman leaves first. The second is whether anyone examined mother and newborn before they left, the one guaranteed chance to find a problem somewhere that can treat it; postnatal contact afterwards is neither universal nor reliably early (Yonemoto et al., 2021).

Bangladesh is an informative setting because its facility transition has been unusually fast. Caesarean section rose from under 3% of births at the turn of the century to around 45% by 2022, and private facilities are several times more likely to operate than public ones (Haque et al., 2025; Nahar et al., 2022). Analyses of the 2019 Multiple Indicator Cluster Survey show antenatal care, private birth and caesarean rising together among urban, better educated and wealthier women (Bhowmik et al., 2023), and Dhaka obstetricians describe repeat caesarean as the default because the alternative cannot be made safe (Hairon et al., 2024). This literature describes the arrival of surgery at scale, not what happens in the hours after it, and every published Bangladeshi analysis of these surveys rests on a single round. We therefore compared the two most recent rounds, asking whether the quality of the facility stay moved with its coverage and, if not, whether facilities had changed their practice or the births arriving in them had changed, stratifying by mode of delivery and by sector.

## 2. Methods

### 2.1. Study design and data source

This was a secondary analysis of two rounds of a repeated nationally representative cross-sectional household survey. The Multiple Indicator Cluster Survey programme is implemented by national statistical offices with UNICEF technical support and uses standard questionnaires, standard indicator definitions and a standard two-stage stratified cluster sample (UNICEF, n.d.). In Bangladesh the surveys are carried out by the Bangladesh Bureau of Statistics with UNICEF Bangladesh. We used the women’s questionnaire of the 2019 round, fielded between January and June 2019, and of the 2025 round (Bangladesh Bureau of Statistics & UNICEF Bangladesh, 2019, 2026). Both rounds sample enumeration areas with probability proportional to size within urban and rural strata of each district, then sample households within each selected area, and administer the women’s questionnaire to every woman aged 15 to 49 years in the selected households. The public-use microdata files of both rounds were obtained from the MICS programme.

### 2.2. Participants

We included women who reported a live birth in the two years before interview and analysed their most recent live birth. Women whose place of delivery was not recorded were excluded from every analysis. The outcomes relating to the facility stay were analysed among women whose most recent birth took place in a health facility. Women whose reported duration of stay carried the don’t know or no response code, or fell outside a plausible range, were excluded from the length-of-stay outcomes only, and women whose pre-discharge check questions were not answered were excluded from the check outcomes only. No imputation was performed.

The study population is women of reproductive age who had given birth, and the newborns whose care is reported by those women. Sex was recorded by the survey as a binary variable and was not separately analysed; the outcomes concern obstetric and postnatal care and therefore apply to people who give birth. We use the terms women and mothers throughout because that is the wording of the survey instrument and of the population it enumerates, and we note that these terms will not describe every person who gives birth.

### 2.3. Harmonisation of the two rounds

Place of delivery is recorded with a detailed code list that the two rounds do not share. In 2019 non-governmental facilities are a single code inside the private block, while in 2025 they occupy a separate block of three codes. Applying either round’s code list to the other therefore misclassifies non-governmental births. We resolved this from each round’s own value labels and counted non-governmental facilities within the private sector in both rounds, which is where the 2019 instrument places them, giving a binary sector variable with the same meaning in each round. Maternal education is recorded in four categories in 2019 and six in 2025; we collapsed the 2025 categories to the 2019 four. Division, place of residence, wealth quintile, age group and parity use identical codes in both rounds. The duration of stay is recorded as a unit and a number, and the number carries 98 for don’t know and 99 for no response; these were treated as missing before any duration was computed, which matters because when the unit is hours those codes would otherwise be read as plausible durations.

### 2.4. Operational definitions

#### Facility birth

a most recent live birth in a government hospital, government clinic or health centre, community clinic, other public facility, private hospital, private clinic, private maternity home, other private medical facility, non-governmental hospital or clinic, or a facility whose public or private status the respondent did not know.

#### Private sector

a facility birth in any private or non-governmental facility; public sector: a facility birth in any government or other public facility.

#### Caesarean birth

the respondent reported that the most recent live birth was delivered by caesarean section.

#### Length of stay

the time between birth and leaving the health facility, as reported by the woman in hours, days or weeks and converted to hours.

#### Stay below the mode-specific minimum

a stay of less than 24 hours after a vaginal facility birth, following the World Health Organization (2022) recommendation for postnatal care, or less than 72 hours after a caesarean facility birth, following the threshold used by Campbell et al. (2016), which is a convention in the comparative literature rather than a WHO recommendation.

#### No pre-discharge check of the baby

the respondent reported that no one checked on the baby’s health before leaving the facility.

#### No pre-discharge check of the mother

the respondent reported that no one checked on her own health before leaving the facility.

#### No pre-discharge check of either

no check of the baby, or no check of the mother, or neither.

#### Four or more antenatal contacts

the respondent reported attending antenatal care and reported four or more visits during the pregnancy.

### 2.5. Outcomes and exposures

The coverage outcome was facility delivery, analysed among all recent live births. The quality outcomes were the stay below the mode-specific minimum and the absence of a pre-discharge check, both analysed among facility births. Because the one-day answer is coded as exactly 24 hours, we also report the proportion of vaginal births below 12 and below 6 hours and of caesarean births below 48 and below 24 hours, cuts that no plausible rounding to whole days can cross, and we report a bounded estimate for the 24-hour threshold. The exposure of primary interest was the survey round. Mode of delivery and sector were treated as stratifying variables rather than as covariates of the round effect, because both lie on the causal path between expanding coverage and the care a woman receives. Covariates were the mother’s age group, education, household wealth quintile, place of residence, parity, four or more antenatal contacts and division.

### 2.6. Statistical analysis

All estimation accounted for the complex survey design, applying each round’s sampling weight and treating the stratum and the primary sampling unit as nested within round, so that no cluster was shared across rounds. Variances were obtained by Taylor linearisation and degrees of freedom were taken as the number of primary sampling units minus the number of strata, which were 2,907 in 2019 and 2,838 in 2025. Prevalence is reported with 95% confidence intervals formed as the estimate plus and minus the 97.5th percentile of the t distribution on those degrees of freedom times the design-based standard error. Adjusted comparisons between rounds are survey logistic regressions fitted on the pooled file with the covariates above and are reported as adjusted odds ratios for 2025 against 2019 with 95% confidence intervals and two-sided P values.

To separate a change in the facilities’ practice from a change in the births arriving in them, we decomposed the change in each quality outcome in the tradition of Oaxaca (1973) and Blinder (1973), implemented by direct standardisation. The outcome was expressed as the weighted sum of stratum-specific rates, the 2025 rates were applied to the 2019 distribution across strata to give a counterfactual, and the difference between the observed 2019 value and that counterfactual was labelled the within-stratum rate component and the remainder the composition component. We ran the decomposition with mode of delivery as the stratum and again with mode of delivery crossed with sector. Confidence intervals for the decomposition are the 2.5th and 97.5th percentiles of 1,000 cluster bootstrap replicates resampling primary sampling units with replacement within stratum within round (Rao & Wu, 1988). To put coverage and quality on one denominator we also expressed each combination of place, mode and quality as a percentage of all live births in the two years before interview. Analyses were performed in Python 3.11 with survey estimators implemented by the authors and validated against published estimates from the same survey rounds. No adjustment was made for multiple comparisons; the stratified and sub-threshold analyses are interpreted as a coherent set rather than as independent tests.

### 2.7. Reporting guideline

We report this study in accordance with the Strengthening the Reporting of Observational Studies in Epidemiology (STROBE) statement for cross-sectional studies (von Elm et al., 2007), with the additional survey-design items that secondary analyses of Multiple Indicator Cluster Survey data require. The completed checklist is provided as Supplementary Checklist S1.

### 2.8. Ethics

This analysis used publicly available, fully anonymised survey microdata in which no individual can be identified. Ethical approval for the Multiple Indicator Cluster Survey and informed consent from participants were obtained by the implementing agencies at the time of data collection.

## 3. Results

### 3.1. Sample

Of 9,285 women with a live birth in the two years before interview in 2019 and 9,542 in 2025, the most recent birth took place in a health facility for 4,815 and 6,675 respectively (Fig. 1). Place of delivery was not recorded for one woman in 2019 and none in 2025. Among facility births, the sector was private, including non-governmental facilities, for 3,362 of 4,815 in 2019 and 4,949 of 6,675 in 2025, and was not recorded for 13 women in 2025. Mode of delivery was recorded for 4,814 of 4,815 in 2019 and for all 6,675 in 2025. Length of stay could not be used for 2 women in 2019 and 23 in 2025, who gave no duration or answered that they did not remember, leaving 4,812 and 6,652 for the stay outcomes; the two pre-discharge check questions were answered for 4,815 and 6,674.

**Fig. 1.**
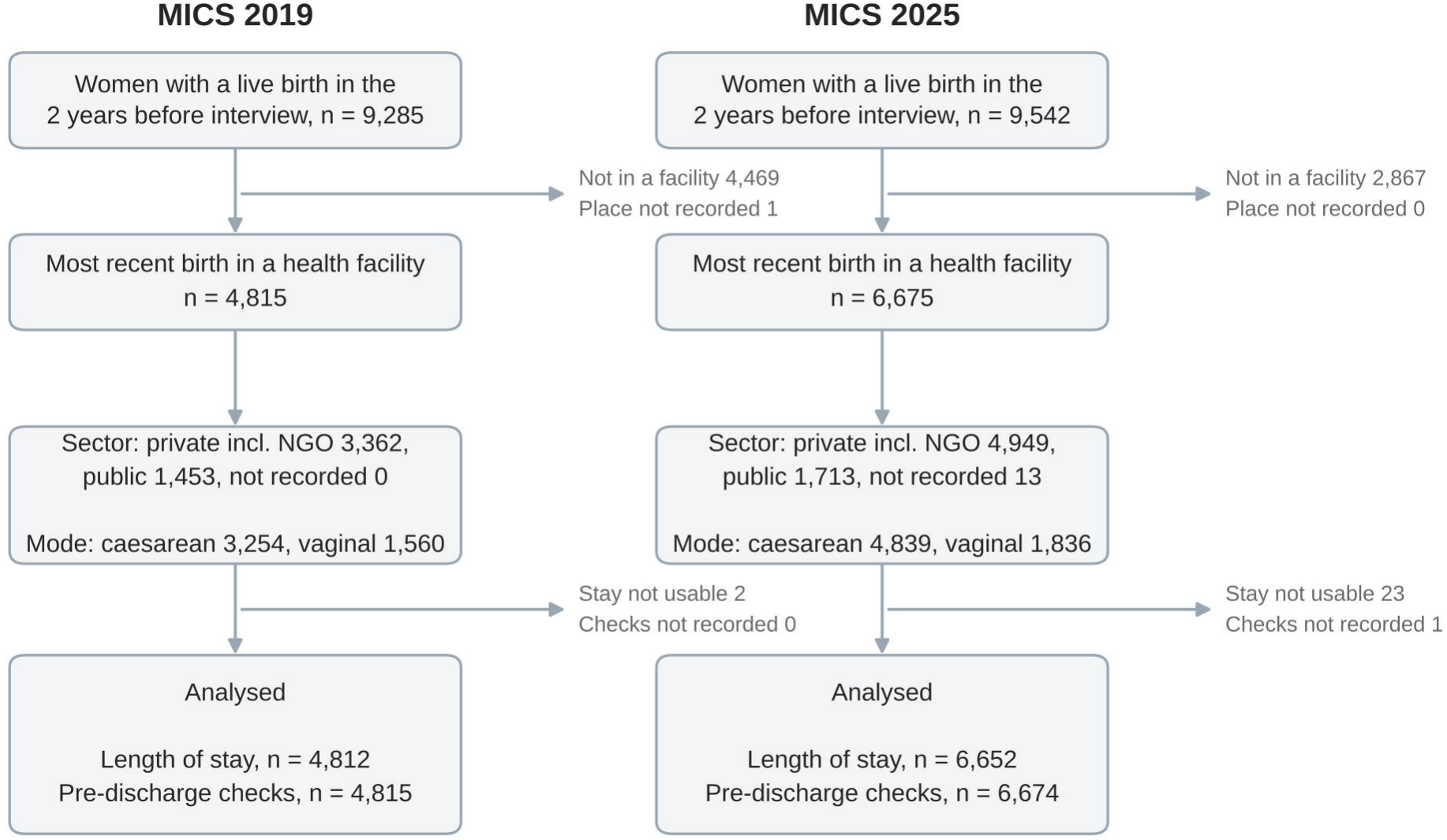
Selection of the analytic samples from the women’s questionnaires of the Bangladesh Multiple Indicator Cluster Surveys of 2019 and 2025. Counts are unweighted. Facility codes follow each round’s own value labels; non-governmental facilities are counted with the private sector in both rounds.

The women who gave birth in the later round were better educated, more urban and more likely to have attended antenatal care (Table 1). The proportion with no formal or only pre-primary education fell from 9.2% to 4.3% and the proportion with higher secondary education or above rose from 17.6% to 24.9%. Urban residence rose from 21.9% to 28.4%, first births from 34.7% to 38.0% of all recent births, and four or more antenatal contacts from 36.9% to 43.3%. The distribution across wealth quintiles and divisions changed little between rounds.

**Table 1.** Characteristics of women with a live birth in the two years before interview, Bangladesh Multiple Indicator Cluster Surveys 2019 and 2025.

| **Characteristic** | **MICS 2019** | **MICS 2025** |
|---|---|---|
| **Women with a live birth in the 2 years before interview, n** | 9,285 | 9,542 |
| **Mother's age, %** |  |  |
| 15 to 19 | 13.6 | 14.4 |
| 20 to 24 | 32.1 | 32.8 |
| 25 to 29 | 27.5 | 26.8 |
| 30 to 34 | 17.6 | 15.7 |
| 35 to 39 | 7.4 | 8.2 |
| 40 to 44 | 1.5 | 1.8 |
| 45 to 49 | 0.4 | 0.3 |
| **Mother's education, %** |  |  |
| Pre-primary or none | 9.2 | 4.3 |
| Primary | 23.2 | 16.6 |
| Secondary | 50.0 | 54.2 |
| Higher secondary or above | 17.6 | 24.9 |
| **Household wealth quintile, %** |  |  |
| Poorest | 21.3 | 18.5 |
| Second | 18.8 | 19.1 |
| Middle | 19.0 | 20.2 |
| Fourth | 19.8 | 21.9 |
| Richest | 21.1 | 20.3 |
| **Urban residence, %** | 21.9 | 28.4 |
| **Division, %** |  |  |
| Barishal | 5.5 | 5.0 |
| Chattogram | 21.6 | 23.8 |
| Dhaka | 24.1 | 25.2 |
| Khulna | 10.1 | 9.9 |
| Mymensingh | 7.7 | 7.9 |
| Rajshahi | 11.7 | 11.2 |
| Rangpur | 10.8 | 10.4 |
| Sylhet | 8.4 | 6.6 |
| **Parity, %** |  |  |
| 1 | 34.7 | 38.0 |
| 2 | 34.1 | 34.1 |
| 3 or more | 31.2 | 27.9 |
| **Four or more antenatal contacts, %** | 36.9 | 43.3 |

Percentages are weighted and are column percentages within each round. Education is the harmonised four-level variable described in Section 2.3. Wealth quintiles are constructed within each round from that round’s own asset data. No significance tests are reported for this table.

### 3.2. Coverage of facility childbirth

Facility delivery rose, and the births it brought in were more often private and more often surgical (Table 2, Fig. 2a). Delivery in a health facility rose from 53.4% of recent births (95% CI 52.1 to 54.7) in 2019 to 71.2% (70.0 to 72.4) in 2025, a difference of 17.8 percentage points, and remained higher in 2025 after adjustment for the mother’s age group, education, household wealth quintile, place of residence, parity, antenatal contacts and division (aOR 2.11, 95% CI 1.94 to 2.30, P<0.001). Among facility births, the private sector accounted for 70.2% (68.6 to 71.8) in 2019 and 76.2% (75.0 to 77.5) in 2025 (aOR 1.45, 1.31 to 1.61, P<0.001), and caesarean section for 67.4% (65.8 to 69.0) and 72.8% (71.5 to 74.1) (aOR 1.39, 1.25 to 1.54, P<0.001).

**Fig. 2.**
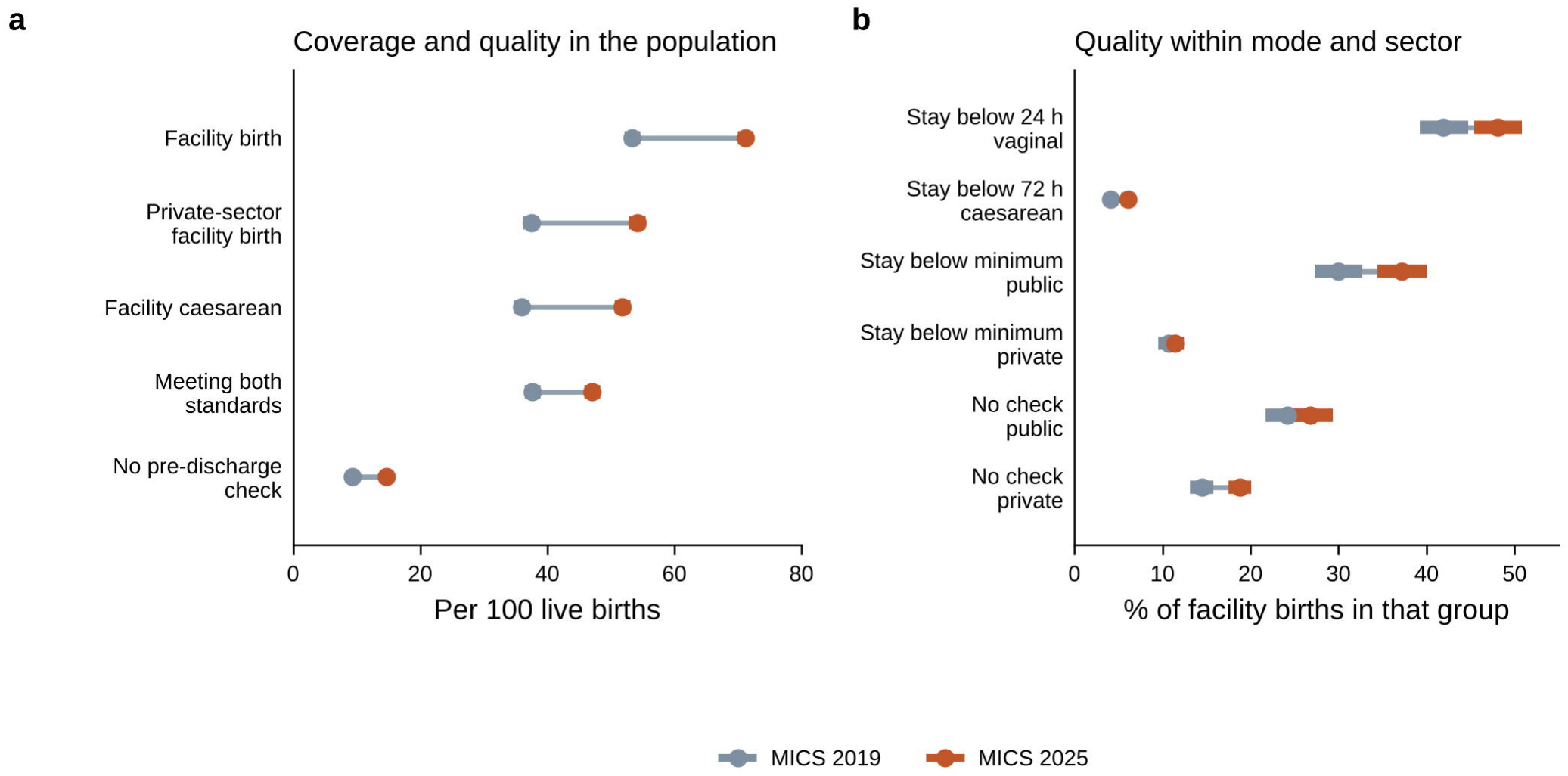
Coverage and quality of facility childbirth in 2019 and 2025. (a) Per 100 live births in the two years before interview, so that coverage and quality share one denominator. (b) Within mode of delivery and within sector among facility births. Thick bars are 95% confidence intervals. Meeting both standards means a stay at or above the mode-specific minimum together with a recorded check of both mother and baby before discharge.

**Table 2.** Coverage of facility childbirth and the quality of the facility stay, by survey round.

| **Outcome** | **MICS 2019, % (95% CI)** | **n 2019** | **MICS 2025, % (95% CI)** | **n 2025** | **Difference, pp** | **aOR (95% CI)** | **P** |
|---|---|---|---|---|---|---|---|
| Facility delivery | 53.4 (52.1 to 54.7) | 9,284 | 71.2 (70.0 to 72.4) | 9,542 | 17.8 | 2.11 (1.94 to 2.30) | <0.001 |
| Private sector \| facility birth | 70.2 (68.6 to 71.8) | 4,815 | 76.2 (75.0 to 77.5) | 6,662 | 6.1 | 1.45 (1.31 to 1.61) | <0.001 |
| Caesarean section \| facility birth | 67.4 (65.8 to 69.0) | 4,814 | 72.8 (71.5 to 74.1) | 6,675 | 5.4 | 1.39 (1.25 to 1.54) | <0.001 |
| Stay below the mode-specific minimum | 16.4 (15.2 to 17.7) | 4,812 | 17.5 (16.4 to 18.6) | 6,652 | 1.1 | 1.04 (0.92 to 1.16) | 0.559 |
| Vaginal, below 24 hours | 41.9 (39.2 to 44.7) | 1,559 | 48.1 (45.4 to 50.8) | 1,830 | 6.1 | 1.25 (1.06 to 1.47) | 0.008 |
| Vaginal, below 12 hours | 36.3 (33.6 to 38.9) | 1,559 | 40.5 (37.8 to 43.1) | 1,830 | 4.2 | 1.17 (0.99 to 1.38) | 0.066 |
| Vaginal, below 6 hours | 24.3 (21.9 to 26.7) | 1,559 | 26.2 (23.9 to 28.5) | 1,830 | 1.9 | 1.04 (0.86 to 1.25) | 0.690 |
| Caesarean, below 72 hours | 4.1 (3.3 to 4.9) | 3,253 | 6.1 (5.3 to 6.9) | 4,822 | 2.0 | 1.54 (1.21 to 1.97) | <0.001 |
| Caesarean, below 48 hours | 2.0 (1.5 to 2.6) | 3,253 | 3.3 (2.8 to 3.9) | 4,822 | 1.3 | 1.70 (1.21 to 2.39) | 0.002 |
| Caesarean, below 24 hours | 1.2 (0.8 to 1.6) | 3,253 | 2.5 (2.0 to 3.1) | 4,822 | 1.3 | 2.18 (1.43 to 3.32) | <0.001 |
| Public sector | 30.0 (27.3 to 32.7) | 1,451 | 37.2 (34.4 to 40.0) | 1,704 | 7.2 | 1.29 (1.08 to 1.54) | 0.006 |
| Private sector | 10.7 (9.5 to 11.9) | 3,361 | 11.4 (10.3 to 12.4) | 4,935 | 0.7 | 1.08 (0.91 to 1.28) | 0.370 |
| No pre-discharge check of either | 17.4 (16.2 to 18.6) | 4,815 | 20.7 (19.5 to 21.8) | 6,674 | 3.3 | 1.22 (1.09 to 1.37) | <0.001 |
| Vaginal birth | 23.4 (21.0 to 25.8) | 1,560 | 26.1 (23.7 to 28.5) | 1,836 | 2.7 | 1.13 (0.93 to 1.38) | 0.203 |
| Caesarean birth | 14.5 (13.1 to 15.9) | 3,254 | 18.6 (17.3 to 20.0) | 4,838 | 4.2 | 1.34 (1.16 to 1.55) | <0.001 |
| Public sector | 24.2 (21.7 to 26.8) | 1,453 | 26.8 (24.3 to 29.4) | 1,712 | 2.6 | 1.11 (0.91 to 1.36) | 0.284 |
| Private sector | 14.5 (13.1 to 15.8) | 3,362 | 18.8 (17.5 to 20.1) | 4,949 | 4.3 | 1.35 (1.17 to 1.56) | <0.001 |
| No pre-discharge check of the mother | 15.1 (14.0 to 16.2) | 4,815 | 18.5 (17.4 to 19.7) | 6,674 | 3.4 | 1.27 (1.12 to 1.43) | <0.001 |
| No pre-discharge check of the baby | 15.4 (14.2 to 16.6) | 4,815 | 16.8 (15.7 to 17.9) | 6,674 | 1.4 | 1.10 (0.97 to 1.24) | 0.131 |

pp, percentage points; aOR, adjusted odds ratio for MICS 2025 against MICS 2019. Facility delivery is estimated among all live births in the two years before interview; every other outcome among facility births, within the stated mode of delivery or sector where one is named. The mode-specific minimum is 24 hours after a vaginal birth and 72 hours after a caesarean. Non-governmental facilities are counted with the private sector. Models adjust for the mother’s age group, education, household wealth quintile, place of residence, parity, four or more antenatal contacts and division. Variances by Taylor linearisation with strata and primary sampling units. P values are two-sided, floored at <0.001.

### 3.3. Length of the facility stay

Taken across all facility births the proportion discharged before the mode-specific minimum did not change, while within each mode of delivery it rose (Table 2, Fig. 2b). The composite was 16.4% (15.2 to 17.7) in 2019 and 17.5% (16.4 to 18.6) in 2025, and the adjusted comparison was null (aOR 1.04, 0.92 to 1.16, P=0.56). Among vaginal facility births, discharge before 24 hours rose from 41.9% (39.2 to 44.7) to 48.1% (45.4 to 50.8) (aOR 1.25, 1.06 to 1.47, P=0.008). Among caesarean births, discharge before 72 hours rose from 4.1% (3.3 to 4.9) to 6.1% (5.3 to 6.9) (aOR 1.54, 1.21 to 1.97, P<0.001).

The cuts below the reporting threshold locate the shift within each mode (Table 2, Fig. 3). Among vaginal births the change was concentrated immediately below 24 hours and attenuated at shorter cuts: discharge before 12 hours rose from 36.3% (33.6 to 38.9) to 40.5% (37.8 to 43.1) (aOR 1.17, 0.99 to 1.38, P=0.066) and discharge before 6 hours from 24.3% (21.9 to 26.7) to 26.2% (23.9 to 28.5) (aOR 1.04, 0.86 to 1.25, P=0.69). Among caesarean births the odds ratio rose as the cut shortened: discharge before 48 hours rose from 2.0% (1.5 to 2.6) to 3.3% (2.8 to 3.9) (aOR 1.70, 1.21 to 2.39, P=0.002) and discharge before 24 hours from 1.2% (0.8 to 1.6) to 2.5% (2.0 to 3.1) (aOR 2.18, 1.43 to 3.32, P<0.001). Every vaginal birth recorded as under 24 hours was reported in hours in both rounds, 639 of 639 in 2019 and 881 of 881 in 2025, while the 569 and 579 answers of one day are coded as exactly 24 hours, so discharge before 24 hours after a vaginal birth is bounded between 41.9% and 78.3% in 2019 and between 48.1% and 79.8% in 2025. The same heaping is more pronounced and less stable for caesarean births: among those with a usable duration, the proportion answering exactly three days rose from 12.9% in 2019 to 30.5% in 2025 (Supplementary Table S2), so the corresponding bound on discharge before 72 hours widens from 4.1% to 19.4% in 2019 but from 6.1% to 38.3% in 2025.

**Fig. 3.**
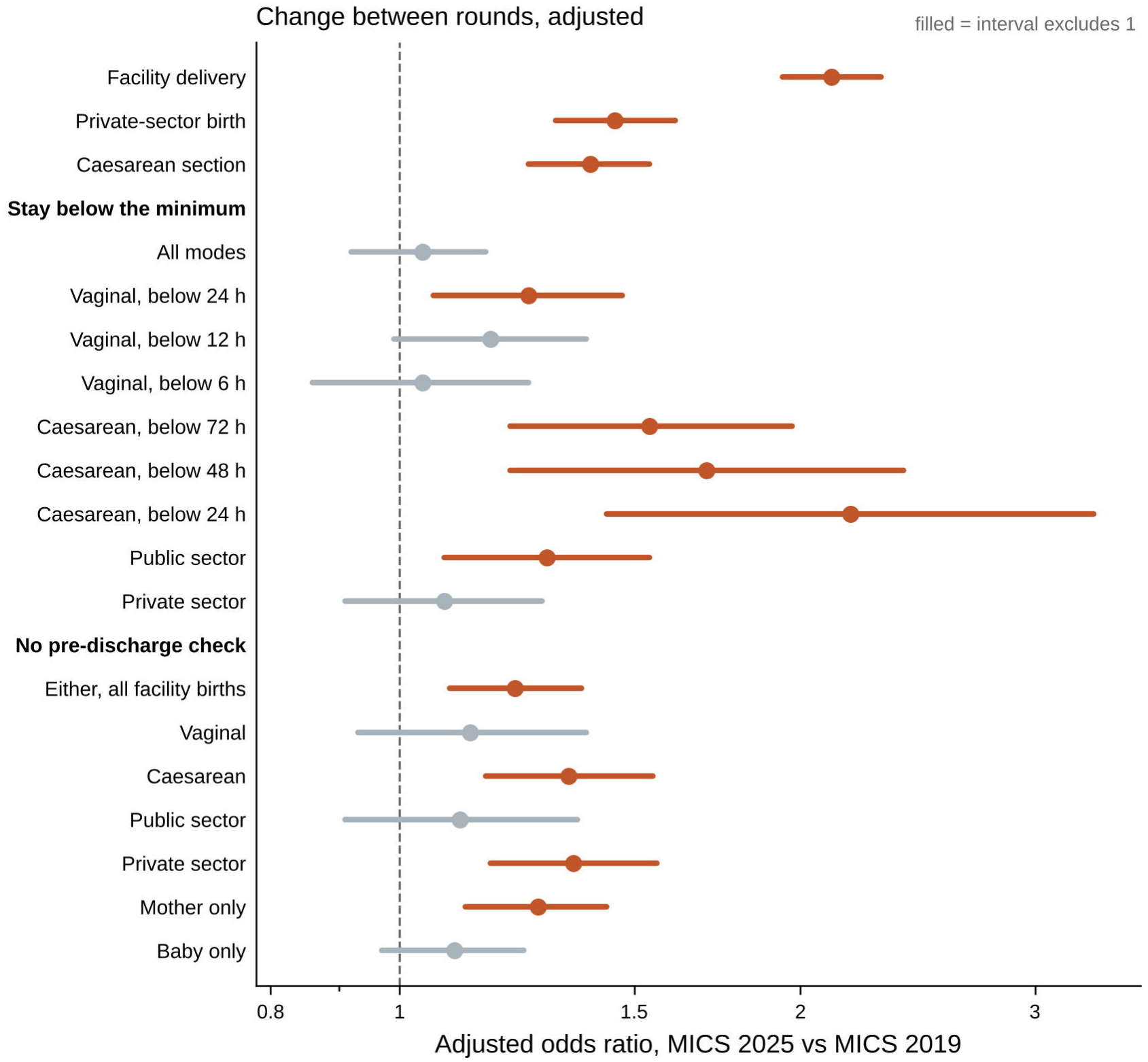
Adjusted odds ratios for MICS 2025 against MICS 2019. Facility delivery is modelled among all recent live births; every other outcome among facility births, within the stated mode of delivery or sector where one is named. Models adjust for the mother’s age group, education, household wealth quintile, place of residence, parity, four or more antenatal contacts and division. Markers are filled where the 95% confidence interval excludes 1.

### 3.4. Pre-discharge checks

Pre-discharge checks became less common, and the mother rather than the baby accounts for the change (Table 2, Fig. 3). No recorded check of either mother or baby before leaving the facility rose from 17.4% of facility births (16.2 to 18.6) to 20.7% (19.5 to 21.8) (aOR 1.22, 1.09 to 1.37, P<0.001). No check of the mother rose from 15.1% (14.0 to 16.2) to 18.5% (17.4 to 19.7) (aOR 1.27, 1.12 to 1.43, P<0.001), while no check of the baby rose from 15.4% (14.2 to 16.6) to 16.8% (15.7 to 17.9) (aOR 1.10, 0.97 to 1.24, P=0.13). By mode of delivery the increase was confined to caesarean births, from 14.5% (13.1 to 15.9) to 18.6% (17.3 to 20.0) (aOR 1.34, 1.16 to 1.55, P<0.001), while among vaginal births it moved from 23.4% (21.0 to 25.8) to 26.1% (23.7 to 28.5) (aOR 1.13, 0.93 to 1.38, P=0.20).

### 3.5. Differences between the public and private sectors

The two sectors differed in both the level and the direction of change, and each deteriorated on the indicator on which it already performed worse (Table 2, Fig. 2b). Discharge before the mode-specific minimum was about three times as common in public as in private facilities in both rounds, and it was in the public sector that it rose, from 30.0% (27.3 to 32.7) to 37.2% (34.4 to 40.0) (aOR 1.29, 1.08 to 1.54, P=0.006), while in the private sector it moved from 10.7% (9.5 to 11.9) to 11.4% (10.3 to 12.4) (aOR 1.08, 0.91 to 1.28, P=0.37). No pre-discharge check of either was the more common failing in public facilities, 24.2% (21.7 to 26.8) against 14.5% (13.1 to 15.8) in private facilities in 2019, and it was in the private sector that it rose, to 18.8% (17.5 to 20.1) (aOR 1.35, 1.17 to 1.56, P<0.001), while in the public sector it moved to 26.8% (24.3 to 29.4) (aOR 1.11, 0.91 to 1.36, P=0.28).

### 3.6. Decomposition of the change in each quality indicator

Decomposing each change into the part the 2025 within-stratum rates would have produced at the 2019 distribution across strata and the part produced by the shift in that distribution shows that the flat composite is a product of the changing case mix (Table 3, Fig. 4). Taking mode of delivery as the stratum, the observed change in discharge before the mode-specific minimum of plus 1.06 percentage points (95% CI minus 0.50 to plus 2.58) comprised a rate component of plus 3.32 points (1.88 to 4.73) and a composition component of minus 2.26 points (minus 3.09 to minus 1.45). For no pre-discharge check of either, the observed change of plus 3.28 points (1.59 to 4.87) comprised a rate component of plus 3.68 points (1.95 to 5.21) and a composition component of minus 0.40 points (minus 0.62 to minus 0.21). Crossing mode of delivery with sector changed these little: the rate components became plus 3.45 points (1.88 to 4.84) and plus 3.79 points (2.10 to 5.57) and the composition components minus 2.39 points (minus 3.23 to minus 1.51) and minus 0.50 points (minus 0.79 to minus 0.24).

**Fig. 4.**
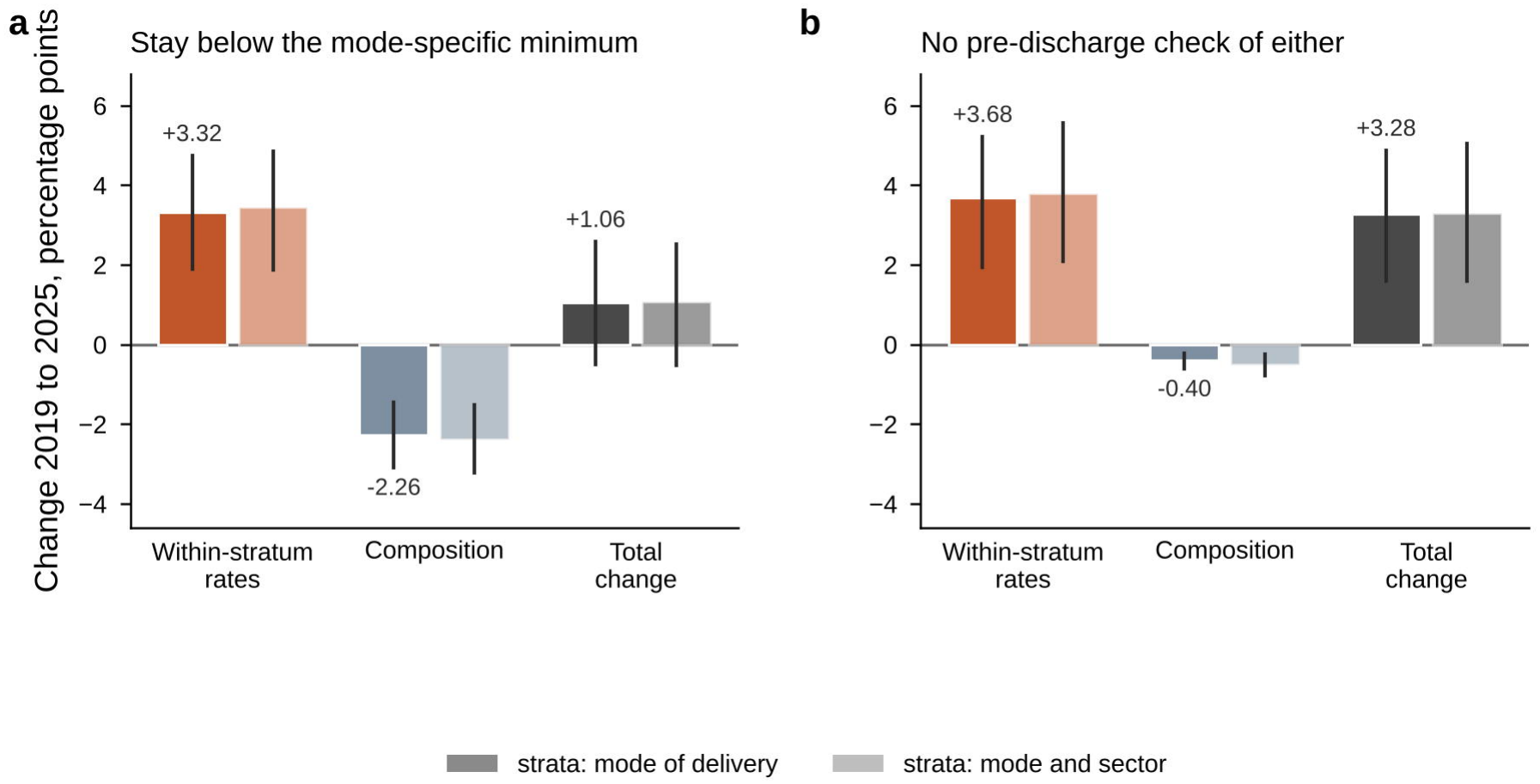
Decomposition of the change in each quality indicator into the part the 2025 within-stratum rates would have produced at the 2019 distribution across strata and the part produced by the shift in that distribution, with mode of delivery alone as the stratum and with mode of delivery crossed with sector. (a) Stay below the mode-specific minimum. (b) No pre-discharge check of either mother or baby. Error bars are the 2.5th and 97.5th percentiles of 1,000 cluster bootstrap replicates resampling primary sampling units within stratum within round; printed values are the mode-only estimates.

**Table 3.**
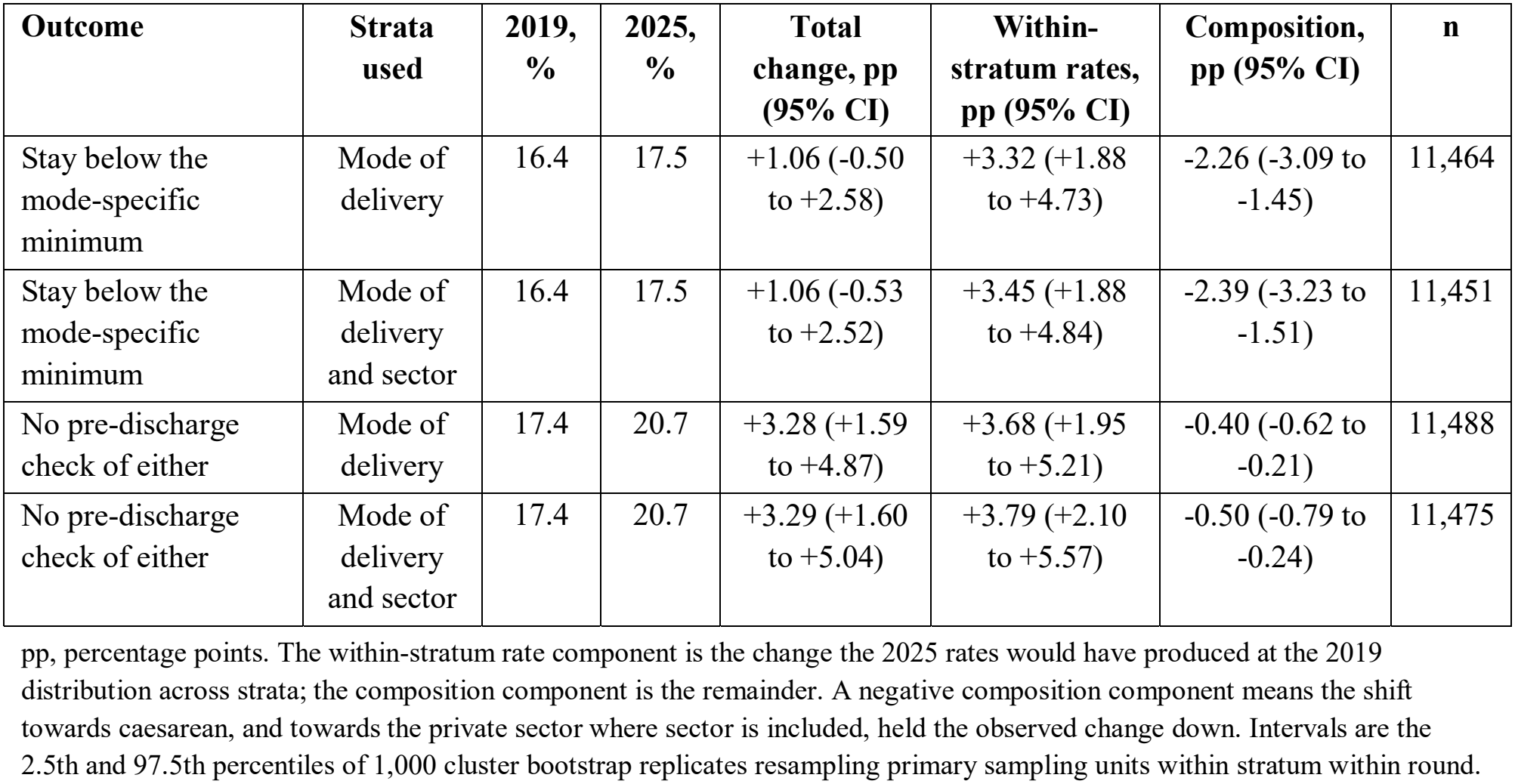
Decomposition of the change in each quality indicator into within-stratum rates and the shift in the composition of facility births.

| **Outcome** | **Strata used** | **2019, %** | **2025, %** | **Total change, pp (95% CI)** | **Within-stratum rates, pp (95% CI)** | **Composition, pp (95% CI)** | **n** |
|---|---|---|---|---|---|---|---|
| Stay below the mode-specific minimum | Mode of delivery | 16.4 | 17.5 | +1.06 (-0.50 to +2.58) | +3.32 (+1.88 to +4.73) | -2.26 (-3.09 to -1.45) | 11,464 |
| Stay below the mode-specific minimum | Mode of delivery and sector | 16.4 | 17.5 | +1.06 (-0.53 to +2.52) | +3.45 (+1.88 to +4.84) | -2.39 (-3.23 to -1.51) | 11,451 |
| No pre-discharge check of either | Mode of delivery | 17.4 | 20.7 | +3.28 (+1.59 to +4.87) | +3.68 (+1.95 to +5.21) | -0.40 (-0.62 to -0.21) | 11,488 |
| No pre-discharge check of either | Mode of delivery and sector | 17.4 | 20.7 | +3.29 (+1.60 to +5.04) | +3.79 (+2.10 to +5.57) | -0.50 (-0.79 to -0.24) | 11,475 |

pp, percentage points. The within-stratum rate component is the change the 2025 rates would have produced at the 2019 distribution across strata; the composition component is the remainder. A negative composition component means the shift towards caesarean, and towards the private sector where sector is included, held the observed change down. Intervals are the 2.5th and 97.5th percentiles of 1,000 cluster bootstrap replicates resampling primary sampling units within stratum within round.

### 3.7. Coverage and quality on a common denominator

Expressed per 100 live births in the two years before interview, so that coverage and quality are counted on the same denominator, both the adequately and the inadequately served grew in absolute terms (Table 4). Facility births rose from 53.4 (52.1 to 54.7) to 71.2 (70.0 to 72.4) per 100, private-sector facility births from 37.5 (36.2 to 38.7) to 54.2 (52.9 to 55.5), and facility caesareans from 36.0 (34.8 to 37.2) to 51.8 (50.6 to 53.1). Facility births meeting both standards, that is a stay at or above the mode-specific minimum together with a recorded check of both mother and baby, rose from 37.6 (36.4 to 38.9) to 47.0 (45.8 to 48.3) per 100. Over the same interval, facility births with a stay below the minimum rose from 8.8 (8.1 to 9.5) to 12.4 (11.6 to 13.2) per 100 and facility births with no pre-discharge check of either mother or baby from 9.3 (8.6 to 10.0) to 14.7 (13.8 to 15.6) per 100, while births outside a health facility fell from 46.6 (45.3 to 47.9) to 28.8 (27.6 to 30.0) per 100.

**Table 4.** Coverage and quality counted on a common denominator, per 100 live births in the two years before interview.

| **Per 100 live births in the 2 years before interview** | **MICS 2019** | **MICS 2025** | **Difference** |
|---|---|---|---|
| Facility birth | 53.4 (52.1 to 54.7) | 71.2 (70.0 to 72.4) | 17.8 |
| Facility birth in the private sector | 37.5 (36.2 to 38.7) | 54.2 (52.9 to 55.5) | 16.7 |
| Facility caesarean | 36.0 (34.8 to 37.2) | 51.8 (50.6 to 53.1) | 15.8 |
| Facility birth meeting both standards | 37.6 (36.4 to 38.9) | 47.0 (45.8 to 48.3) | 9.4 |
| Facility birth with a stay below the minimum | 8.8 (8.1 to 9.5) | 12.4 (11.6 to 13.2) | 3.6 |
| Facility birth with no pre-discharge check of either | 9.3 (8.6 to 10.0) | 14.7 (13.8 to 15.6) | 5.4 |
| Birth outside a health facility | 46.6 (45.3 to 47.9) | 28.8 (27.6 to 30.0) | -17.8 |

Each row is the weighted percentage of all live births in the two years before interview that fall in that category, so coverage and quality are counted on the same denominator. Meeting both standards means a stay at or above the mode-specific minimum together with a recorded check of both mother and baby before discharge.

## 4. Discussion

This study asked whether the quality of childbirth care inside Bangladeshi facilities kept pace with the speed at which births moved into them. Coverage of facility delivery is the indicator by which national progress is judged, but it cannot say whether a woman who reaches a facility stays long enough to be looked after and is examined before she leaves. Both are recorded in the same surveys that produce the coverage figure, and neither has been reported for Bangladesh before.

Facility delivery rose steeply and the births it added were disproportionately surgical and private, so the facility sector of 2025 is not a larger version of that of 2019. Bhowmik et al. (2023) found these features correlated and concentrated among advantaged women, and Haque et al. (2025) eight times the adjusted odds of caesarean in private facilities. Our figures extend both: both shares rose again, and more than half of all Bangladeshi births are now private-sector facility births. The incentive structure proposed as the mechanism is supported by the accounts obstetricians gave Hairon et al. (2024). A facility birth in 2025 therefore means something different from one in 2019, and indicators that pool across mode of delivery will not notice.

The national indicator of an adequate stay did not change, and that stability is an artefact. Across all facility births the proportion discharged before the mode-specific minimum was flat, yet within vaginal and within caesarean births it rose, because caesarean, held to a longer threshold but crossing it far less often, grew as a share of the denominator. The decomposition quantifies the illusion: within-stratum rates alone would have raised the indicator by more than three percentage points, and the case mix removed about two thirds of that. Crossing mode with sector barely changed it, so the masking is a mode effect. Campbell et al. (2016) anticipated this in insisting on mode-specific thresholds; our finding shows why that matters for trend analysis, and cautions any country tracking a composite postnatal indicator through rising caesarean use.

Within each mode the stay shortened, and the patterns suggest different causes. After vaginal birth the increase sat immediately below 24 hours and faded at shorter cuts, the signature of a boundary being crossed rather than a general compression of care. After caesarean the opposite gradient appeared, discharge within 24 hours of major abdominal surgery more than doubling: a small group, but the one in which early discharge is least defensible. Kitil et al. (2024) found early post-caesarean discharge in Ethiopia associated with poverty, distance and lack of insurance, which implicates the demand side too. We cannot distinguish a woman sent home from one who chose to leave.

Pre-discharge checks became less common, and the mother was the one missed. The newborn check held steady while the maternal check deteriorated, consistent with a routine organised around the baby, and it matters because maternal risk is concentrated in exactly the window the check covers and because the Cochrane review of postpartum home visiting found the evidence on mortality very uncertain (Yonemoto et al., 2021). The sectors failed differently and each worsened at its own failing: early discharge was three times as common in public facilities and rose there, while missed checks rose in private ones, which points to different remedies.

Counted on one denominator, the expansion did real good and left real gaps. Facility births meeting both standards rose substantially per 100 births, while those with no pre-discharge check rose by more than half. Reporting only the first is what the Lancet Global Health Commission warned against (Kruk et al., 2018), and the framing of Miller et al. (2016) fits closely: too much too soon and too little too late, in the same facilities and often for the same woman.

### 4.1. Strengths and limitations

The principal strength of this analysis is that it compares two large nationally representative samples with an identical, internationally standardised instrument, and that it asks of the second round a question the first round can answer in the same terms. Stratifying by mode of delivery and by sector throughout, rather than adjusting for them, keeps the clinically meaningful comparison intact and is what exposed the divergence between the composite indicator and its components. Harmonisation was done from each round’s own value labels rather than from an assumption that the code lists match, which identified a change in the coding of non-governmental facilities that would otherwise have misclassified more than a hundred facility births in 2019 as births outside a facility, and a don’t know code in the duration question that would otherwise have been read as a duration. The decomposition separates a change in what facilities do from a change in who arrives at them, and was run with two different stratum definitions to show that the conclusion does not depend on the choice.

The limitations are substantial. The design compares two independent cross-sections, so it supports statements about change at national and subgroup level but not about individual women, and nothing here identifies a cause of the change; the associations we report are adjusted for the characteristics recorded in the survey and remain open to confounding by anything that is not, including obstetric complications, gestational age, birthweight and the clinical indication for surgery, each of which bears directly on how long a stay is appropriate. The length of stay is reported by the woman up to two years after the birth and is heaped on whole days, and the 24-hour threshold sits exactly on that heap, so the level of the vaginal estimate is bounded rather than point-identified; we report both bounds, and the direction of change holds at either. The 72-hour threshold for caesarean is a convention taken from the comparative literature and not a WHO recommendation, and it is the estimate most exposed to the three-day heap, whose size changed between rounds: the proportion of caesarean births answering exactly three days rose from 12.9% to 30.5%, so the bound on that threshold is not merely wide but widens asymmetrically across rounds. For that reason the caesarean claim rests on the 48-hour and 24-hour cuts, which no rounding to whole days can reach. The pre-discharge check is a single question about whether anyone checked, with nothing about what was checked or by whom, so it measures the occurrence of a contact and not its content, and a facility could improve the content while this indicator worsened. Reporting by the woman is also subject to recall and to social desirability, and although both rounds used the same wording we cannot exclude a change in how the questions were understood or administered between them. Finally, sector is recorded as the type of facility and not its size, level or ownership arrangement, so the public and private categories each contain very heterogeneous institutions.

## 5. Conclusions

Between 2019 and 2025 the proportion of Bangladeshi births taking place in a health facility rose by nearly eighteen percentage points, and the care received inside those facilities, as measured by the length of the stay and by whether mother and baby were checked before discharge, did not improve with it. Within each mode of delivery the stay grew shorter and the check grew less likely, and the national composite indicator concealed the first of these because the mix of births shifted towards caesarean over the same interval. The two sectors deteriorated on different measures, early discharge in public facilities and missed checks in private ones, which suggests that a single national remedy would miss one of them. These are associations from two cross-sections and they cannot establish why the change occurred, but they do establish that coverage and these two measures of quality moved in opposite directions, and that a country monitoring facility birth alone would not have seen it. Routine reporting of postnatal indicators should be stratified by mode of delivery, and the length of stay and the pre-discharge check are inexpensive additions to the set of indicators by which the facility transition is judged.

## Supporting information

STOBE

## Acknowledgements

The authors thank the Bangladesh Bureau of Statistics and UNICEF Bangladesh for conducting the Multiple Indicator Cluster Surveys and releasing the microdata, and the participating households for their time.

## CRediT author contributions

Conceptualization: M.K.H.; Methodology: M.K.H., A.S.; Software: M.K.H.; Formal analysis: M.K.H.; Validation: M.K.H., S.M.A.H.; Data curation: M.K.H.; Visualization: M.K.H.; Writing - original draft: M.K.H., A.S.; Writing - review and editing: M.K.I., F.S.H., S.M.A.H., K.A., R.K.G., K.u.B.; Supervision: K.u.B.; Project administration: A.S. All authors read and approved the final manuscript and agree to be accountable for all aspects of the work.

## Data availability

The data analysed in this study are the Bangladesh Multiple Indicator Cluster Survey 2019 and 2025 public-use microdata files, which are owned by the Bangladesh Bureau of Statistics and distributed by UNICEF. The authors are not permitted to deposit or redistribute these files, so they cannot be placed in a repository by us. They are available free of charge to any researcher who registers and agrees to the terms of use at https://mics.unicef.org/surveys, which is how the authors obtained them.

## Use of artificial intelligence

Claude (anthropic) was used to assist in language editing, clarity enhancement, and formatting of this manuscript. The authors reviewed, verified, and approved all content to ensure accuracy and integrity. No AI tool was used for data analysis, interpretation, or the generation of scientific findings.

## Supplementary material

Supplementary Checklist S1. STROBE checklist for cross-sectional studies, with the item locations in this manuscript and the additional survey-design items.

Supplementary Table S1. Full coefficients of every adjusted model reported in Table 2.

Supplementary Table S2. Distribution of the reported length of stay by unit and mode of delivery in each round, with the counts underlying the bounded estimate.

