## Supplementary material for "Facility childbirth and the quality of the facility stay in Bangladesh, 2019 to 2025: a repeated cross-sectional analysis of two nationally representative surveys": STOBE

**Supplementary Checklist S1. STROBE statement,**

| **Section** | **Item** | **Recommendation** | **Location in manuscript** |
| --- | --- | --- | --- |
| Title and abstract | 1a | Indicate the study design with a commonly used term in the title or the abstract | Title; Abstract, first sentences |
|  | 1b | Provide in the abstract an informative and balanced summary of what was done and what was found | Abstract |
| Introduction | 2 | Explain the scientific background and rationale for the investigation being reported | Introduction, paragraphs 1 to 3 |
|  | 3 | State specific objectives, including any prespecified hypotheses | Introduction, final paragraph |
| Methods | 4 | Present key elements of study design early in the paper | Methods, Study design and data source |
|  | 5 | Describe the setting, locations, and relevant dates, including periods of recruitment, exposure, follow-up, and data collection | Methods, Study design and data source |
|  | 6a | Give the eligibility criteria, and the sources and methods of selection of participants | Methods, Participants; Fig 1 |
|  | 7 | Clearly define all outcomes, exposures, predictors, potential confounders, and effect modifiers; give diagnostic criteria if applicable | Methods, Operational definitions; Methods, Outcomes and exposures |
|  | 8 | For each variable of interest, give sources of data and details of methods of assessment; describe comparability of assessment methods if there is more than one group | Methods, Operational definitions; Methods, Harmonisation of the two rounds. Every variable is self-reported by the woman in a standard interviewer-administered questionnaire identical in the two rounds. |
|  | 9 | Describe any efforts to address potential sources of bias | Methods, Harmonisation of the two rounds; Strengths and limitations, second paragraph |
|  | 10 | Explain how the study size was arrived at | Methods, Participants; Fig 1. The sample size is fixed by the two survey rounds and no power calculation was performed; the minimum detectable difference is implied by the confidence intervals in Table 2. |
|  | 11 | Explain how quantitative variables were handled in the analyses, and which groupings were chosen and why | Methods, Harmonisation of the two rounds; Methods, Operational definitions |
|  | 12a | Describe all statistical methods, including those used to control for confounding | Methods, Statistical analysis |
|  | 12b | Describe any methods used to examine subgroups and interactions | Methods, Outcomes and exposures; Methods, Statistical analysis. Mode of delivery and sector are stratifying variables rather than covariates, with the reason given. |
|  | 12c | Explain how missing data were addressed | Methods, Statistical analysis; Results, paragraphs 4 to 7; Tables 2 and 3; Figs 2 to 4 |
|  | 12d | If applicable, describe analytical methods taking account of sampling strategy | Methods, Participants; Methods, Statistical analysis. Complete-case analysis; no imputation. Amounts missing are in Fig 1. |
|  | 12e | Describe any sensitivity analyses | Methods, Statistical analysis, final sentences; Results, paragraph 5 (sub-threshold cuts and the bounded estimate); Results, paragraph 8 (decomposition under two stratum definitions) |
| Results | 13a | Report numbers of individuals at each stage of the study | Results, paragraph 1; Fig 1 |
|  | 13b | Give reasons for non-participation at each stage | Fig 1 |
|  | 13c | Consider use of a flow diagram | Fig 1 |
|  | 14a | Give characteristics of study participants and information on exposures and potential confounders | Results, paragraph 2; Table 1 |
|  | 14b | Indicate number of participants with missing data for each variable of interest | Fig 1; S2 Table |
|  | 15 | Report numbers of outcome events or summary measures | Results, paragraphs 3 to 7; Tables 2 and 4; S2 Table |
|  | 16a | Give unadjusted estimates and, if applicable, confounder-adjusted estimates and their precision; make clear which confounders were adjusted for and why they were included | Table 2 (unadjusted prevalence and adjusted odds ratios); S1 Table (full coefficients); Methods, Statistical analysis for the covariate set |
|  | 16b | Report category boundaries when continuous variables were categorized | Methods, Operational definitions; Methods, Outcomes and exposures |
|  | 16c | If relevant, consider translating estimates of relative risk into absolute risk for a meaningful time period | Table 2, difference in percentage points; Table 4, per 100 live births |
|  | 17 | Report other analyses done, such as analyses of subgroups and interactions, and sensitivity analyses | Results, paragraphs 5 to 9; Tables 3 and 4; Figs 2 to 4 |
| Discussion | 18 | Summarise key results with reference to study objectives | Discussion, paragraph 1; Conclusions |
|  | 19 | Discuss limitations of the study, taking into account sources of potential bias or imprecision; discuss both direction and magnitude of any potential bias | Strengths and limitations, second paragraph |
|  | 20 | Give a cautious overall interpretation of results considering objectives, limitations, multiplicity of analyses, results from similar studies, and other relevant evidence | Discussion, paragraphs 2 to 7; Conclusions |
|  | 21 | Discuss the generalisability of the results | Strengths and limitations, first paragraph; Discussion, paragraph 7 |
| Other information | 22 | Give the source of funding and the role of the funders | Funding |

**Additional items for a secondary analysis of complex survey data**

| **Survey item** | **Recommendation** | **Location in manuscript** |
| --- | --- | --- |
| S1 | State the sampling design, including stratification and clustering, and the stage at which each unit was selected. | Methods, Study design and data source |
| S2 | State how sampling weights were applied and how variances were estimated, including the degrees of freedom. | Methods, Statistical analysis |
| S3 | State how variables were harmonised across survey rounds and report any coding change that affects comparability. | Methods, Harmonisation of the two rounds; Strengths and limitations, first paragraph |
