## Supplementary material for "Facility childbirth and the quality of the facility stay in Bangladesh, 2019 to 2025: a repeated cross-sectional analysis of two nationally representative surveys": Supp. table 1

**Supplementary Table S1. Full coefficients of every adjusted model reported in Table 2.**

aOR, adjusted odds ratio. Every model is a survey logistic regression fitted on the pooled file of both rounds, accounting for the sampling weight, the stratum and the primary sampling unit nested within round. Reference categories: MICS 2019; age 15 to 19 years; pre-primary education or none; poorest wealth quintile; rural residence; fewer than four antenatal contacts; parity 1; Barishal division. Variances by Taylor linearisation. P values are two-sided, floored at <0.001.

**Facility delivery (all recent births) (n = 18,825)**

| **Term** | **aOR (95% CI)** | **P value** |
| --- | --- | --- |
| Intercept | 0.19 (0.15 to 0.23) | <0.001 |
| MICS 2025 (ref MICS 2019) | 2.11 (1.94 to 2.30) | <0.001 |
| Age 20 to 24 | 1.26 (1.10 to 1.44) | <0.001 |
| Age 25 to 29 | 1.59 (1.35 to 1.86) | <0.001 |
| Age 30 to 34 | 1.97 (1.63 to 2.37) | <0.001 |
| Age 35 to 39 | 1.97 (1.60 to 2.44) | <0.001 |
| Age 40 to 44 | 2.29 (1.56 to 3.36) | <0.001 |
| Age 45 to 49 | 2.08 (0.97 to 4.47) | 0.060 |
| Primary | 1.21 (1.02 to 1.43) | 0.029 |
| Secondary | 1.97 (1.67 to 2.32) | <0.001 |
| Higher secondary or above | 3.24 (2.67 to 3.94) | <0.001 |
| Second quintile | 1.41 (1.26 to 1.58) | <0.001 |
| Middle quintile | 1.84 (1.64 to 2.07) | <0.001 |
| Fourth quintile | 2.42 (2.13 to 2.75) | <0.001 |
| Richest quintile | 4.03 (3.43 to 4.73) | <0.001 |
| Urban residence | 0.95 (0.85 to 1.06) | 0.329 |
| Four or more antenatal contacts | 2.82 (2.58 to 3.08) | <0.001 |
| Parity 2 | 0.60 (0.53 to 0.67) | <0.001 |
| Parity 3 or more | 0.35 (0.31 to 0.41) | <0.001 |
| Chattogram | 1.24 (1.05 to 1.47) | 0.011 |
| Dhaka | 1.48 (1.25 to 1.75) | <0.001 |
| Khulna | 2.99 (2.50 to 3.59) | <0.001 |
| Mymensingh | 1.11 (0.91 to 1.36) | 0.300 |
| Rajshahi | 2.15 (1.79 to 2.58) | <0.001 |
| Rangpur | 1.46 (1.22 to 1.74) | <0.001 |
| Sylhet | 1.00 (0.82 to 1.23) | 0.978 |

**Private sector | facility birth (n = 11,477)**

| **Term** | **aOR (95% CI)** | **P value** |
| --- | --- | --- |
| Intercept | 0.85 (0.61 to 1.19) | 0.341 |
| MICS 2025 (ref MICS 2019) | 1.45 (1.31 to 1.61) | <0.001 |
| Age 20 to 24 | 1.03 (0.88 to 1.21) | 0.703 |
| Age 25 to 29 | 1.13 (0.94 to 1.35) | 0.201 |
| Age 30 to 34 | 1.08 (0.87 to 1.34) | 0.476 |
| Age 35 to 39 | 1.11 (0.85 to 1.45) | 0.449 |
| Age 40 to 44 | 1.16 (0.72 to 1.86) | 0.535 |
| Age 45 to 49 | 0.96 (0.34 to 2.68) | 0.936 |
| Primary | 1.49 (1.14 to 1.93) | 0.003 |
| Secondary | 1.86 (1.45 to 2.39) | <0.001 |
| Higher secondary or above | 2.33 (1.78 to 3.05) | <0.001 |
| Second quintile | 1.15 (0.98 to 1.35) | 0.081 |
| Middle quintile | 1.49 (1.27 to 1.74) | <0.001 |
| Fourth quintile | 1.63 (1.38 to 1.93) | <0.001 |
| Richest quintile | 2.34 (1.94 to 2.81) | <0.001 |
| Urban residence | 0.72 (0.64 to 0.81) | <0.001 |
| Four or more antenatal contacts | 1.19 (1.08 to 1.32) | <0.001 |
| Parity 2 | 0.97 (0.85 to 1.11) | 0.653 |
| Parity 3 or more | 0.93 (0.78 to 1.11) | 0.406 |
| Chattogram | 0.74 (0.60 to 0.90) | 0.004 |
| Dhaka | 1.17 (0.94 to 1.44) | 0.156 |
| Khulna | 1.40 (1.12 to 1.74) | 0.003 |
| Mymensingh | 0.75 (0.57 to 1.00) | 0.049 |
| Rajshahi | 0.92 (0.74 to 1.15) | 0.478 |
| Rangpur | 0.83 (0.67 to 1.03) | 0.085 |
| Sylhet | 0.43 (0.33 to 0.54) | <0.001 |

**Caesarean | facility birth (n = 11,489)**

| **Term** | **aOR (95% CI)** | **P value** |
| --- | --- | --- |
| Intercept | 0.80 (0.57 to 1.11) | 0.184 |
| MICS 2025 (ref MICS 2019) | 1.39 (1.25 to 1.54) | <0.001 |
| Age 20 to 24 | 1.26 (1.08 to 1.46) | 0.003 |
| Age 25 to 29 | 1.66 (1.39 to 1.99) | <0.001 |
| Age 30 to 34 | 1.62 (1.32 to 2.00) | <0.001 |
| Age 35 to 39 | 1.83 (1.41 to 2.37) | <0.001 |
| Age 40 to 44 | 1.59 (1.02 to 2.49) | 0.042 |
| Age 45 to 49 | 2.93 (1.08 to 7.97) | 0.035 |
| Primary | 1.15 (0.87 to 1.51) | 0.319 |
| Secondary | 1.37 (1.07 to 1.77) | 0.014 |
| Higher secondary or above | 1.70 (1.29 to 2.24) | <0.001 |
| Second quintile | 1.29 (1.10 to 1.51) | 0.001 |
| Middle quintile | 1.51 (1.29 to 1.78) | <0.001 |
| Fourth quintile | 1.52 (1.29 to 1.79) | <0.001 |
| Richest quintile | 2.00 (1.66 to 2.41) | <0.001 |
| Urban residence | 0.83 (0.73 to 0.94) | 0.002 |
| Four or more antenatal contacts | 1.47 (1.32 to 1.62) | <0.001 |
| Parity 2 | 0.88 (0.78 to 1.00) | 0.051 |
| Parity 3 or more | 0.67 (0.56 to 0.79) | <0.001 |
| Chattogram | 0.44 (0.36 to 0.55) | <0.001 |
| Dhaka | 1.23 (1.00 to 1.52) | 0.051 |
| Khulna | 1.44 (1.16 to 1.79) | <0.001 |
| Mymensingh | 0.96 (0.72 to 1.28) | 0.788 |
| Rajshahi | 1.06 (0.85 to 1.32) | 0.611 |
| Rangpur | 0.98 (0.78 to 1.23) | 0.887 |
| Sylhet | 0.44 (0.34 to 0.56) | <0.001 |

**Stay below minimum | facility birth (n = 11,464)**

| **Term** | **aOR (95% CI)** | **P value** |
| --- | --- | --- |
| Intercept | 0.25 (0.17 to 0.37) | <0.001 |
| MICS 2025 (ref MICS 2019) | 1.04 (0.92 to 1.16) | 0.559 |
| Age 20 to 24 | 0.86 (0.71 to 1.03) | 0.107 |
| Age 25 to 29 | 0.76 (0.61 to 0.94) | 0.011 |
| Age 30 to 34 | 0.79 (0.62 to 1.02) | 0.071 |
| Age 35 to 39 | 0.76 (0.56 to 1.02) | 0.070 |
| Age 40 to 44 | 0.65 (0.39 to 1.10) | 0.109 |
| Age 45 to 49 | 0.38 (0.10 to 1.35) | 0.135 |
| Primary | 1.00 (0.73 to 1.36) | 0.988 |
| Secondary | 0.91 (0.68 to 1.23) | 0.556 |
| Higher secondary or above | 0.78 (0.57 to 1.08) | 0.133 |
| Second quintile | 0.96 (0.80 to 1.15) | 0.647 |
| Middle quintile | 0.83 (0.69 to 1.01) | 0.063 |
| Fourth quintile | 0.80 (0.66 to 0.97) | 0.020 |
| Richest quintile | 0.60 (0.48 to 0.75) | <0.001 |
| Urban residence | 1.17 (1.02 to 1.35) | 0.028 |
| Four or more antenatal contacts | 0.72 (0.64 to 0.81) | <0.001 |
| Parity 2 | 1.19 (1.02 to 1.38) | 0.023 |
| Parity 3 or more | 1.51 (1.23 to 1.86) | <0.001 |
| Chattogram | 1.94 (1.51 to 2.48) | <0.001 |
| Dhaka | 1.03 (0.80 to 1.32) | 0.815 |
| Khulna | 0.73 (0.56 to 0.94) | 0.016 |
| Mymensingh | 1.36 (0.96 to 1.92) | 0.079 |
| Rajshahi | 1.39 (1.07 to 1.80) | 0.013 |
| Rangpur | 1.42 (1.09 to 1.85) | 0.010 |
| Sylhet | 1.93 (1.45 to 2.57) | <0.001 |

**Stay below 24 h | vaginal (n = 3,389)**

| **Term** | **aOR (95% CI)** | **P value** |
| --- | --- | --- |
| Intercept | 0.41 (0.24 to 0.70) | 0.001 |
| MICS 2025 (ref MICS 2019) | 1.25 (1.06 to 1.47) | 0.008 |
| Age 20 to 24 | 0.95 (0.74 to 1.22) | 0.680 |
| Age 25 to 29 | 0.91 (0.67 to 1.24) | 0.568 |
| Age 30 to 34 | 0.81 (0.56 to 1.16) | 0.245 |
| Age 35 to 39 | 0.80 (0.51 to 1.23) | 0.309 |
| Age 40 to 44 | 0.67 (0.32 to 1.43) | 0.303 |
| Age 45 to 49 | 0.34 (0.06 to 1.89) | 0.216 |
| Primary | 1.31 (0.86 to 2.00) | 0.211 |
| Secondary | 1.38 (0.92 to 2.06) | 0.118 |
| Higher secondary or above | 1.18 (0.75 to 1.86) | 0.473 |
| Second quintile | 1.18 (0.92 to 1.52) | 0.195 |
| Middle quintile | 1.10 (0.85 to 1.43) | 0.454 |
| Fourth quintile | 0.96 (0.74 to 1.24) | 0.738 |
| Richest quintile | 0.69 (0.50 to 0.94) | 0.019 |
| Urban residence | 0.92 (0.76 to 1.13) | 0.441 |
| Four or more antenatal contacts | 0.77 (0.66 to 0.91) | 0.002 |
| Parity 2 | 1.42 (1.14 to 1.77) | 0.002 |
| Parity 3 or more | 1.77 (1.32 to 2.38) | <0.001 |
| Chattogram | 1.43 (1.02 to 2.02) | 0.040 |
| Dhaka | 1.15 (0.80 to 1.64) | 0.462 |
| Khulna | 1.09 (0.75 to 1.58) | 0.655 |
| Mymensingh | 1.80 (1.09 to 2.97) | 0.023 |
| Rajshahi | 1.63 (1.13 to 2.36) | 0.010 |
| Rangpur | 1.69 (1.14 to 2.49) | 0.008 |
| Sylhet | 1.41 (0.95 to 2.09) | 0.084 |

**Stay below 72 h | caesarean (n = 8,075)**

| **Term** | **aOR (95% CI)** | **P value** |
| --- | --- | --- |
| Intercept | 0.05 (0.02 to 0.11) | <0.001 |
| MICS 2025 (ref MICS 2019) | 1.54 (1.21 to 1.97) | <0.001 |
| Age 20 to 24 | 0.94 (0.63 to 1.39) | 0.747 |
| Age 25 to 29 | 1.08 (0.67 to 1.72) | 0.761 |
| Age 30 to 34 | 1.31 (0.76 to 2.23) | 0.330 |
| Age 35 to 39 | 1.35 (0.71 to 2.55) | 0.362 |
| Age 40 to 44 | 0.78 (0.18 to 3.41) | 0.743 |
| Age 45 to 49 | 1.29 (0.16 to 10.78) | 0.811 |
| Primary | 0.70 (0.34 to 1.44) | 0.330 |
| Secondary | 0.63 (0.32 to 1.23) | 0.174 |
| Higher secondary or above | 0.65 (0.32 to 1.32) | 0.237 |
| Second quintile | 1.19 (0.74 to 1.92) | 0.461 |
| Middle quintile | 1.17 (0.73 to 1.88) | 0.502 |
| Fourth quintile | 1.31 (0.83 to 2.06) | 0.251 |
| Richest quintile | 1.35 (0.83 to 2.20) | 0.231 |
| Urban residence | 1.36 (1.06 to 1.74) | 0.014 |
| Four or more antenatal contacts | 1.03 (0.80 to 1.32) | 0.842 |
| Parity 2 | 0.78 (0.56 to 1.07) | 0.126 |
| Parity 3 or more | 0.77 (0.48 to 1.23) | 0.273 |
| Chattogram | 1.11 (0.69 to 1.79) | 0.662 |
| Dhaka | 1.18 (0.76 to 1.84) | 0.468 |
| Khulna | 0.59 (0.35 to 0.98) | 0.041 |
| Mymensingh | 0.89 (0.45 to 1.77) | 0.750 |
| Rajshahi | 1.44 (0.90 to 2.32) | 0.129 |
| Rangpur | 1.29 (0.77 to 2.16) | 0.324 |
| Sylhet | 0.73 (0.37 to 1.42) | 0.346 |

**No check of either | facility birth (n = 11,489)**

| **Term** | **aOR (95% CI)** | **P value** |
| --- | --- | --- |
| Intercept | 0.34 (0.23 to 0.50) | <0.001 |
| MICS 2025 (ref MICS 2019) | 1.22 (1.09 to 1.37) | <0.001 |
| Age 20 to 24 | 1.26 (1.05 to 1.50) | 0.011 |
| Age 25 to 29 | 1.31 (1.06 to 1.61) | 0.012 |
| Age 30 to 34 | 1.24 (0.97 to 1.58) | 0.087 |
| Age 35 to 39 | 1.40 (1.04 to 1.87) | 0.025 |
| Age 40 to 44 | 1.26 (0.76 to 2.08) | 0.365 |
| Age 45 to 49 | 0.70 (0.21 to 2.30) | 0.558 |
| Primary | 0.99 (0.72 to 1.35) | 0.946 |
| Secondary | 0.98 (0.73 to 1.32) | 0.906 |
| Higher secondary or above | 0.84 (0.61 to 1.15) | 0.267 |
| Second quintile | 0.91 (0.76 to 1.09) | 0.287 |
| Middle quintile | 0.91 (0.76 to 1.09) | 0.331 |
| Fourth quintile | 0.86 (0.72 to 1.04) | 0.119 |
| Richest quintile | 0.64 (0.52 to 0.80) | <0.001 |
| Urban residence | 0.93 (0.80 to 1.07) | 0.307 |
| Four or more antenatal contacts | 0.70 (0.63 to 0.79) | <0.001 |
| Parity 2 | 0.97 (0.84 to 1.12) | 0.703 |
| Parity 3 or more | 1.01 (0.83 to 1.23) | 0.908 |
| Chattogram | 0.59 (0.47 to 0.73) | <0.001 |
| Dhaka | 0.93 (0.75 to 1.16) | 0.521 |
| Khulna | 0.54 (0.43 to 0.67) | <0.001 |
| Mymensingh | 0.85 (0.63 to 1.16) | 0.305 |
| Rajshahi | 1.18 (0.95 to 1.48) | 0.138 |
| Rangpur | 0.71 (0.56 to 0.89) | 0.004 |
| Sylhet | 0.62 (0.47 to 0.82) | <0.001 |

**No check of the mother | facility birth (n = 11,489)**

| **Term** | **aOR (95% CI)** | **P value** |
| --- | --- | --- |
| Intercept | 0.30 (0.20 to 0.44) | <0.001 |
| MICS 2025 (ref MICS 2019) | 1.27 (1.12 to 1.43) | <0.001 |
| Age 20 to 24 | 1.25 (1.04 to 1.50) | 0.018 |
| Age 25 to 29 | 1.24 (1.00 to 1.54) | 0.049 |
| Age 30 to 34 | 1.27 (0.98 to 1.63) | 0.066 |
| Age 35 to 39 | 1.40 (1.03 to 1.89) | 0.031 |
| Age 40 to 44 | 1.42 (0.85 to 2.37) | 0.178 |
| Age 45 to 49 | 0.76 (0.22 to 2.68) | 0.674 |
| Primary | 1.04 (0.75 to 1.45) | 0.799 |
| Secondary | 1.03 (0.76 to 1.41) | 0.846 |
| Higher secondary or above | 0.89 (0.64 to 1.25) | 0.511 |
| Second quintile | 0.85 (0.70 to 1.02) | 0.088 |
| Middle quintile | 0.90 (0.75 to 1.08) | 0.245 |
| Fourth quintile | 0.86 (0.71 to 1.04) | 0.121 |
| Richest quintile | 0.60 (0.47 to 0.75) | <0.001 |
| Urban residence | 0.88 (0.76 to 1.03) | 0.105 |
| Four or more antenatal contacts | 0.68 (0.61 to 0.77) | <0.001 |
| Parity 2 | 0.96 (0.83 to 1.12) | 0.629 |
| Parity 3 or more | 1.00 (0.82 to 1.23) | 0.987 |
| Chattogram | 0.58 (0.46 to 0.74) | <0.001 |
| Dhaka | 0.92 (0.73 to 1.16) | 0.468 |
| Khulna | 0.55 (0.43 to 0.69) | <0.001 |
| Mymensingh | 0.75 (0.55 to 1.02) | 0.070 |
| Rajshahi | 1.19 (0.95 to 1.50) | 0.135 |
| Rangpur | 0.71 (0.55 to 0.90) | 0.005 |
| Sylhet | 0.62 (0.46 to 0.83) | 0.002 |

**No check of the baby | facility birth (n = 11,489)**

| **Term** | **aOR (95% CI)** | **P value** |
| --- | --- | --- |
| Intercept | 0.32 (0.21 to 0.48) | <0.001 |
| MICS 2025 (ref MICS 2019) | 1.10 (0.97 to 1.24) | 0.131 |
| Age 20 to 24 | 1.16 (0.96 to 1.39) | 0.126 |
| Age 25 to 29 | 1.26 (1.01 to 1.57) | 0.039 |
| Age 30 to 34 | 1.19 (0.92 to 1.54) | 0.184 |
| Age 35 to 39 | 1.19 (0.87 to 1.62) | 0.289 |
| Age 40 to 44 | 1.01 (0.59 to 1.75) | 0.962 |
| Age 45 to 49 | 0.82 (0.25 to 2.72) | 0.744 |
| Primary | 0.91 (0.66 to 1.27) | 0.596 |
| Secondary | 0.98 (0.72 to 1.34) | 0.923 |
| Higher secondary or above | 0.81 (0.58 to 1.13) | 0.218 |
| Second quintile | 0.90 (0.74 to 1.09) | 0.267 |
| Middle quintile | 0.92 (0.76 to 1.12) | 0.408 |
| Fourth quintile | 0.88 (0.73 to 1.07) | 0.195 |
| Richest quintile | 0.66 (0.52 to 0.84) | <0.001 |
| Urban residence | 0.89 (0.76 to 1.04) | 0.146 |
| Four or more antenatal contacts | 0.67 (0.59 to 0.76) | <0.001 |
| Parity 2 | 0.93 (0.80 to 1.08) | 0.365 |
| Parity 3 or more | 1.01 (0.83 to 1.24) | 0.896 |
| Chattogram | 0.56 (0.44 to 0.71) | <0.001 |
| Dhaka | 0.97 (0.78 to 1.22) | 0.807 |
| Khulna | 0.53 (0.42 to 0.67) | <0.001 |
| Mymensingh | 0.90 (0.65 to 1.24) | 0.520 |
| Rajshahi | 1.25 (0.99 to 1.58) | 0.058 |
| Rangpur | 0.73 (0.57 to 0.93) | 0.013 |
| Sylhet | 0.62 (0.46 to 0.84) | 0.002 |
