## Supplementary material for "Facility childbirth and the quality of the facility stay in Bangladesh, 2019 to 2025: a repeated cross-sectional analysis of two nationally representative surveys": supp. table 2

**Supplementary Table S2. Distribution of the reported length of stay by unit and mode of delivery in each round.**

Percentages are of facility births with a usable duration in that round and mode, and are unweighted counts. A duration is not usable when the respondent gave the don’t know or no response code, or a value outside a plausible range for the unit given. Answers of exactly one day are coded as exactly 24 hours and answers of exactly three days as exactly 72 hours, which is why these two rows are reported: they sit on the thresholds that define the primary outcome and they determine the width of the bounded estimates given in the Results.

| **Round** | **Mode of delivery** | **Reported duration** | **n** | **% of usable** |
| --- | --- | --- | --- | --- |
| 2019 | Vaginal | Total with a usable duration | 1,559 |  |
| 2019 | Vaginal | Reported in hours | 639 | 41.0 |
| 2019 | Vaginal | Reported in days | 895 | 57.4 |
| 2019 | Vaginal | Reported in weeks | 25 | 1.6 |
| 2019 | Vaginal | Answered exactly one day | 569 | 36.5 |
| 2019 | Vaginal | Answered exactly three days | 84 | 5.4 |
| 2019 | Vaginal | Duration not usable | 1 |  |
| 2019 | Caesarean | Total with a usable duration | 3,253 |  |
| 2019 | Caesarean | Reported in hours | 41 | 1.3 |
| 2019 | Caesarean | Reported in days | 2,832 | 87.1 |
| 2019 | Caesarean | Reported in weeks | 380 | 11.7 |
| 2019 | Caesarean | Answered exactly one day | 27 | 0.8 |
| 2019 | Caesarean | Answered exactly three days | 421 | 12.9 |
| 2019 | Caesarean | Duration not usable | 1 |  |
| 2025 | Vaginal | Total with a usable duration | 1,830 |  |
| 2025 | Vaginal | Reported in hours | 881 | 48.1 |
| 2025 | Vaginal | Reported in days | 910 | 49.7 |
| 2025 | Vaginal | Reported in weeks | 39 | 2.1 |
| 2025 | Vaginal | Answered exactly one day | 579 | 31.6 |
| 2025 | Vaginal | Answered exactly three days | 101 | 5.5 |
| 2025 | Vaginal | Duration not usable | 6 |  |
| 2025 | Caesarean | Total with a usable duration | 4,822 |  |
| 2025 | Caesarean | Reported in hours | 108 | 2.2 |
| 2025 | Caesarean | Reported in days | 4,376 | 90.8 |
| 2025 | Caesarean | Reported in weeks | 338 | 7.0 |
| 2025 | Caesarean | Answered exactly one day | 35 | 0.7 |
| 2025 | Caesarean | Answered exactly three days | 1,472 | 30.5 |
| 2025 | Caesarean | Duration not usable | 17 |  |
